# Effects of *Lactiplantibacillus plantarum* DT88 on fecal microplastics and gut ecology: a 60-day randomized, double-blind, placebo-controlled trial

**DOI:** 10.64898/2026.12.24.26371417

**Authors:** Haichuan Li, Qi Zhao, Chitong Rao, Xudong Lei, Zeyuan Ma, Yin Hong, Mingqing Zhang, Tian Qiu, Shu Luo, Shangxuan Deng, Lijuan Zhang, Haoqian Zhang, Ying Zhang

**Affiliations:** School of Public Health, Lanzhou University, Lanzhou, Gansu, China; Bluepha Co., Ltd., Shanghai, China; Sun Yat-sen University Cancer Center Gansu Hospital, Lanzhou, Gansu, China; The First Hospital of Lanzhou University, Lanzhou, Gansu, China; Medical Experimental Center, Lanzhou University, Lanzhou, Gansu, China

**Keywords:** microplastics, *Lactiplantibacillus plantarum* DT88, randomized controlled trial, gut microbiota

## Abstract

Microplastics (MPs) are persistent environmental contaminants and a ubiquitous source of human exposure, yet strategies to reduce the body burden remain scarce. We assessed whether *Lactiplantibacillus plantarum* DT88, a strain isolated from the traditional fermented food “Yucha”, reduces gut MPs and remodels gut ecology in adults. In this randomized, double-blind, placebo-controlled trial, 68 adults aged 18-45 years were randomly assigned to DT88 (1×10^10^ CFU/day) or placebo for 60 days. Fecal MPs were quantified by Raman micro-spectroscopy and blood MPs by pyrolysis gas chromatography-mass spectrometry. And gut microbiota, fecal metabolome and blood biochemistry were also tested. Fecal total MPs decreased from 33.15 to 6.02 items/g dry weight in the DT88 group. Relative to placebo, the DT88-attributable reduction was 19.11 items/g, and 8.85 items/g for polyethylene. Blood MPs showed no significant change. Thirteen bacterial and 26 fungal genera shifted, and 269 fecal metabolites changed. The prolactin and fasting blood glucose increased mildly within the normal range. Overall, the DT88 supplementation increased fecal clearance of MPs, particularly polyethylene, drawing down the gut MPs load so that the day-60 fecal concentration fell; this was achieved without dietary or behavioral restriction. To our knowledge, this is the first probiotic intervention to complete translation from animal models to humans and offers a scalable strategy for reducing the gut burden of MPs and their associated pollutants (Registration: ChiCTR2300078354).

## Introduction

Global plastic production has exceeded 8 billion tonnes since the 1950s, and much of the resulting waste has fragmented into microplastics (MPs) ^[1]^. MPs, conventionally defined as plastic particles smaller than 5 mm, are ubiquitous in marine and freshwater systems, soil, air and food, and enter the human body through ingestion, inhalation and dermal contact ^[2,3]^. Particles have been detected in human feces, blood, placenta, lung, liver, kidney, carotid plaque and brain, indicating that they cross the intestinal barrier and distribute across multiple compartments ^[4-14]^.

The health effects of MPs rest mainly on toxicological and epidemiological evidence. In animals, MPs exposure induces intestinal inflammation, oxidative stress, barrier injury and microbial dysbiosis ^[2,15-17]^, whereas human studies have associated MPs burden with cardiovascular events and inflammatory bowel disease ^[18,19]^. Reducing exposure through dietary and behavioral restriction, avoiding plastic packaging, takeaway food and seafood, is costly and difficult to sustain. Plastics are embedded in daily life and MPs are ubiquitous in ecosystems, so exposure is effectively unavoidable. Eliminating MPs that have already accumulated in the body, and thereby limiting the toxicity of their associated co-contaminants, is therefore a more realistic target.

Probiotics, particularly *L. plantarum*, offer a candidate approach. *L. plantarum* can adsorb and co-aggregate MPs and promote their fecal excretion, thereby counteracting the effects of MPs and their associated contaminants ^[15-17,20]^. However, the evidence derives largely from in vitro screening and from acute, high-dose rodent studies in which exposure concentrations, contaminant mixtures and exposure patterns far exceed those encountered by humans. Whether a strain can lower the MPs burden in the human gut remains unproven, and human randomized trials are therefore needed.

DT88 is an *L. plantarum* strain that we isolated from “Yucha”, a traditional fermented food. Such foods harbor dense lactic acid bacteria and are a natural source of strains with adsorbent and gut-health-promoting potential. In vitro, DT88 adsorbs MPs of various polymers and sizes. And in mice, it accelerates fecal MPs excretion and attenuates MPs-induced intestinal inflammation ^[15]^. Other groups have also reported that *L. plantarum* reduces the intestinal toxicity of MPs ^[16,17]^. These findings remain confined to in vitro and animal models, with doses and exposure patterns that differ from those in humans. To assess its effect in humans, we conducted the first completed randomized, double-blind, placebo-controlled trial of 60-day DT88 supplementation on fecal MPs, with parallel assessment of blood MPs, gut microbiota, fecal metabolome and blood biochemistry.

## Results

### 2.1 Baseline characteristics of the participants

Between November and December 2023, 68 adults were enrolled and randomly assigned. No adverse or serious adverse events were recorded during the trial. Three participants withdrew because they could not attend sample collection, and two had adherence below 95%. These five were excluded after randomization, and the remaining 63 participants (placebo, n=33; DT88, n=30) were analyzed (Fig. 1). Baseline characteristics were similar between groups, including age (30.15±6.55 vs 32.07±5.58 years), male sex (17/33 vs 15/30), BMI (23.53±4.63 vs 24.01±3.31 kg/m^2^) and MPs exposure frequency (31.24±6.09 vs 29.15±7.57 times per week; all *p* >0.05; Table 1). Intakes of macronutrients, micronutrients and dietary fiber did not differ between groups (Table S1).

**Figure 1.**
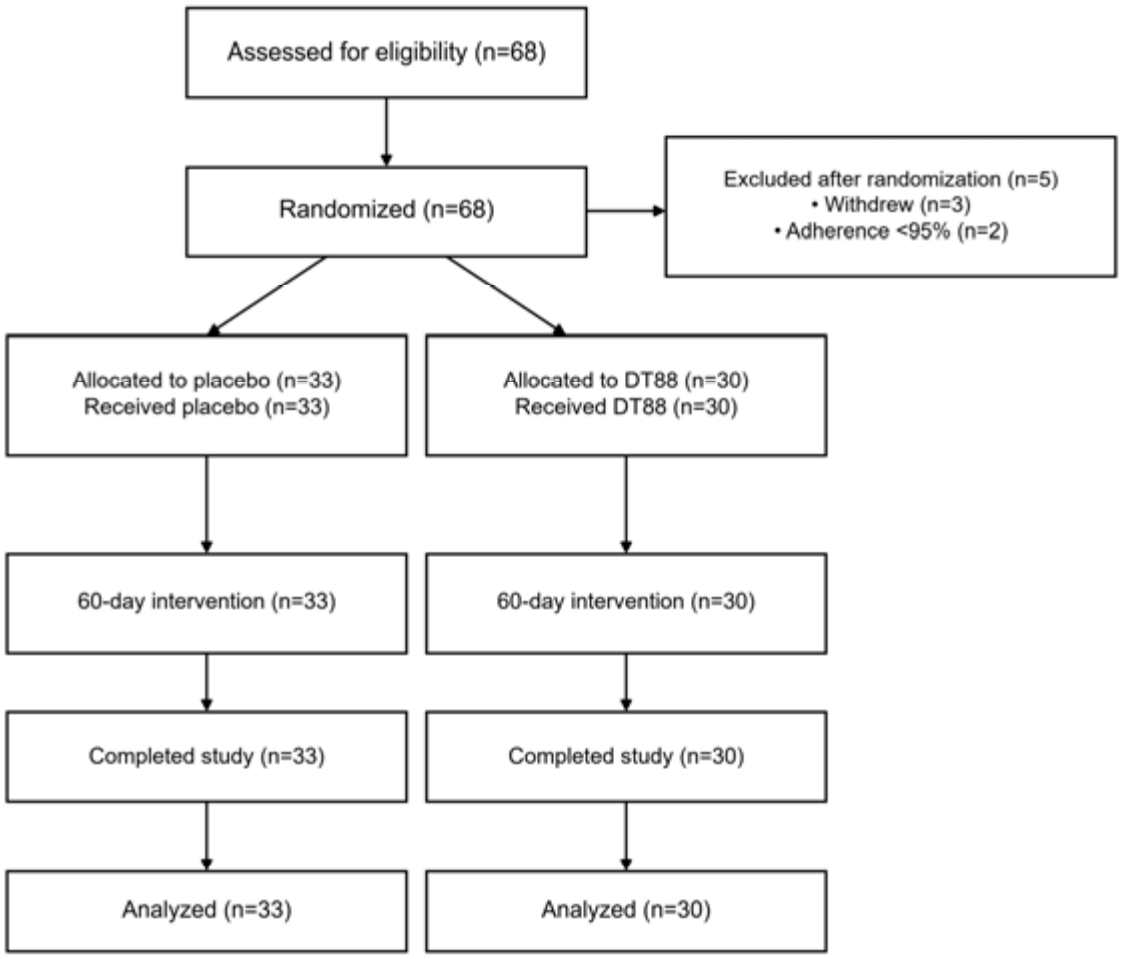
Participant flow. Sixty-eight adults were enrolled and randomly assigned; five were excluded after randomization (three withdrew because they could not attend sample collection and two had adherence below 95%), and 63 were analyzed (placebo, n=33; DT88, n=30).

**Table 1.** Baseline characteristics of the participants.

| **Characteristic** | **Placebo (n=33)** | **DT88 (n=30)** | ***p*** |
|---|---|---|---|
| Age, years | 30.15 ± 6.55 | 32.07 ± 5.58 | 0.215 |
| Male sex | 17 (51.52) | 15 (50.00) | 1.000 |
| Female sex | 16 (48.48) | 15 (50.00) | 1.000 |
| BMI, kg/m<sup>2</sup> | 23.53 ± 4.63 | 24.01 ± 3.31 | 0.631 |
| Han ethnicity | 32 (96.97) | 30 (100.00) | 1.000 |
| Other ethnicity | 1 (3.03) | 0 | 1.000 |
| MPs exposure frequency, times/week | 31.24 ± 6.09 | 29.15 ± 7.57 | 0.280 |

Values are mean ± s.d. or n (%). BMI, body mass index; MPs, microplastics.

### 2.2 DT88 supplementation reduced fecal MPs

Seven MPs polymers were identified in feces, including polyethylene (PE), polypropylene (PP), polyethylene terephthalate glycol (PETG), polyethylene terephthalate (PET), ethylene-vinyl acetate (EVA), polyamide (PA) and polystyrene (PS). Particles occurred as sheets, fragments, fibers and other shapes, with diameters of 18.5-1,200 μm (Figs S1 and S2). At baseline, PE accounted for 34.3% of particles, PETG for 23.0%, PP for 19.4%, PET for 13.6%, EVA for 4.0%, PA for 3.0% and PS for 2.7% (Fig. S2A). Particles smaller than 100 μm were the most frequent size class (30.7%), followed by 100-200 μm (30.6%), >500 μm (13.2%), 300-400 μm (10.7%), 200-300 μm (10.4%) and 400-500 μm (4.4%) (Fig. S2B). Fibers accounted for 34.3% of particles, sheets for 26.7%, fragments for 23.6% and other shapes for 15.3% (Fig. S2C). And 69.6% were not colored and 30.4% were colored (Fig. S2D). At baseline, fecal total MPs and each polymer, size class, shape and colour category did not differ significantly between groups (all *p*>0.05). For total MPs, the median was 14.51 (IQR 4.91–36.65) vs 6.94 (IQR 1.39-20.04) items/g dry weight (DT88 vs placebo; *p*=0.116), and for PE, 7.07 (IQR 1.90-15.62) vs 2.78 (IQR 0.00-11.75) items/g (*p*=0.147).

After 60 days, fecal total MPs fell from 33.15 to 6.02 items/g dry weight in the DT88 group and from 18.73 to 10.72 items/g in the placebo group (*p*=0.025). PE fell from 11.68 to 2.56 items/g in the DT88 group and from 6.11 to 5.84 items/g in the placebo group (*p*=0.037, Fig. 2). Using the mean change in the placebo group as the reference, the DT88-attributable reduction was 19.11 items/g for total MPs, corresponding to 70.5% of the total decline. And 8.85 items/g for PE, corresponding to 97% (Fig. 3). In addition, paired blood samples were available for 44 participants (placebo n=21; DT88 n=23). PE and PVC dominated blood MPs (96.7% of total mass at baseline; 94.9% at day 60). Total blood MPs did not differ between groups (*p*=0.320, Fig. S3).

**Figure 2.**
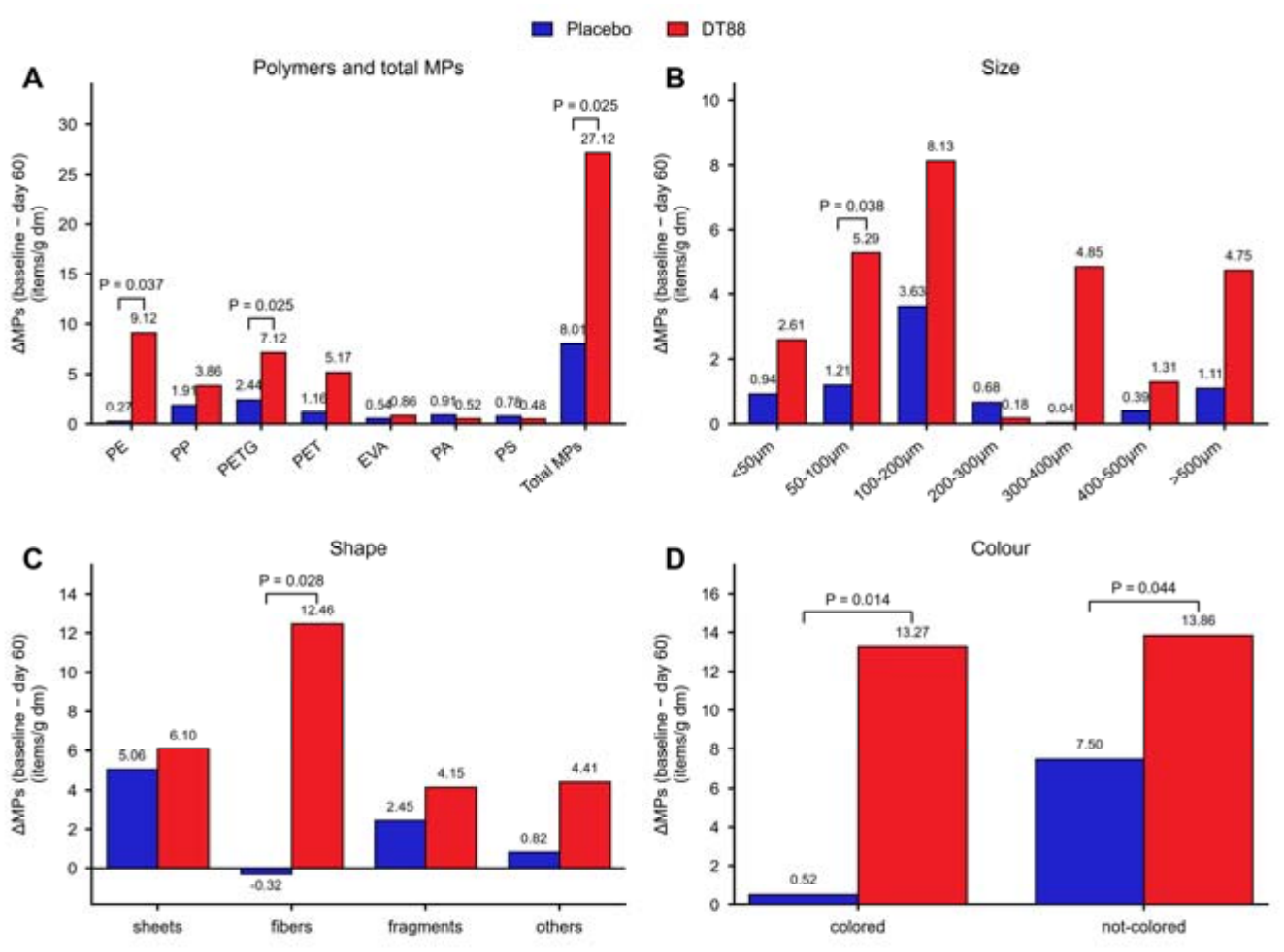
Changes in fecal microplastics by polymer (A), size (B), shape (C) and color (D).

**Figure 3.**
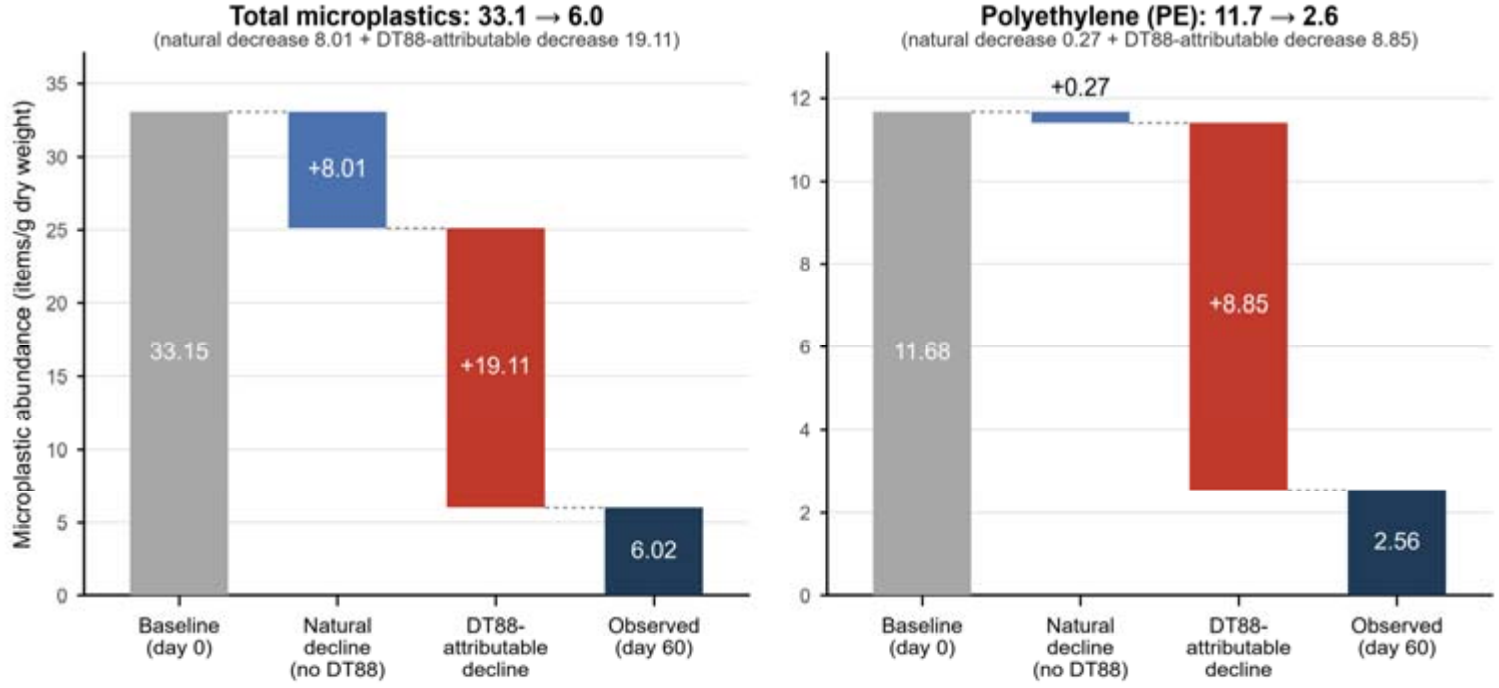
Changes in total fecal microplastics (left) and polyethylene (right). Grey, baseline; blue, change in participants not receiving DT88; red, change in the DT88 group; dark blue, observed day-60 value.

### 2.3 DT88 supplementation improved the gut microbiota and host metabolism

Supplementation did not alter the α- or β-diversity and compenet of bacterial or fungal communities (Figs S4-S7). At the genus level, non-parametric Wilcoxon tests with a 50% relative-abundance threshold were used to identify taxa associated with DT88. Thirteen bacterial genera changed (*p*<0.05), six increasing and seven decreasing. *Haemophilus, Dialister, Turicibacter, Collinsella, Ligilactobacillus* and *Erysipelatoclostridium* increased, whereas *Lachnospiraceae_UCG_010*, Incertae Sedis, CAG_56, *Eubacterium_eligens_group, Oscillibacter, Agathobacter* and *Gemella* decreased (Fig. 4). Twenty-six fungal genera changed (*p*<0.05), *Hansfordia, Trichocladium, Baudoinia, Dactylonectria* and *Phialophora* increased, whereas *Curvularia, Cladorrhinum, Saccharomyces, Mucor* and *Acremonium* decreased (Fig. 5).

**Figure 4.**
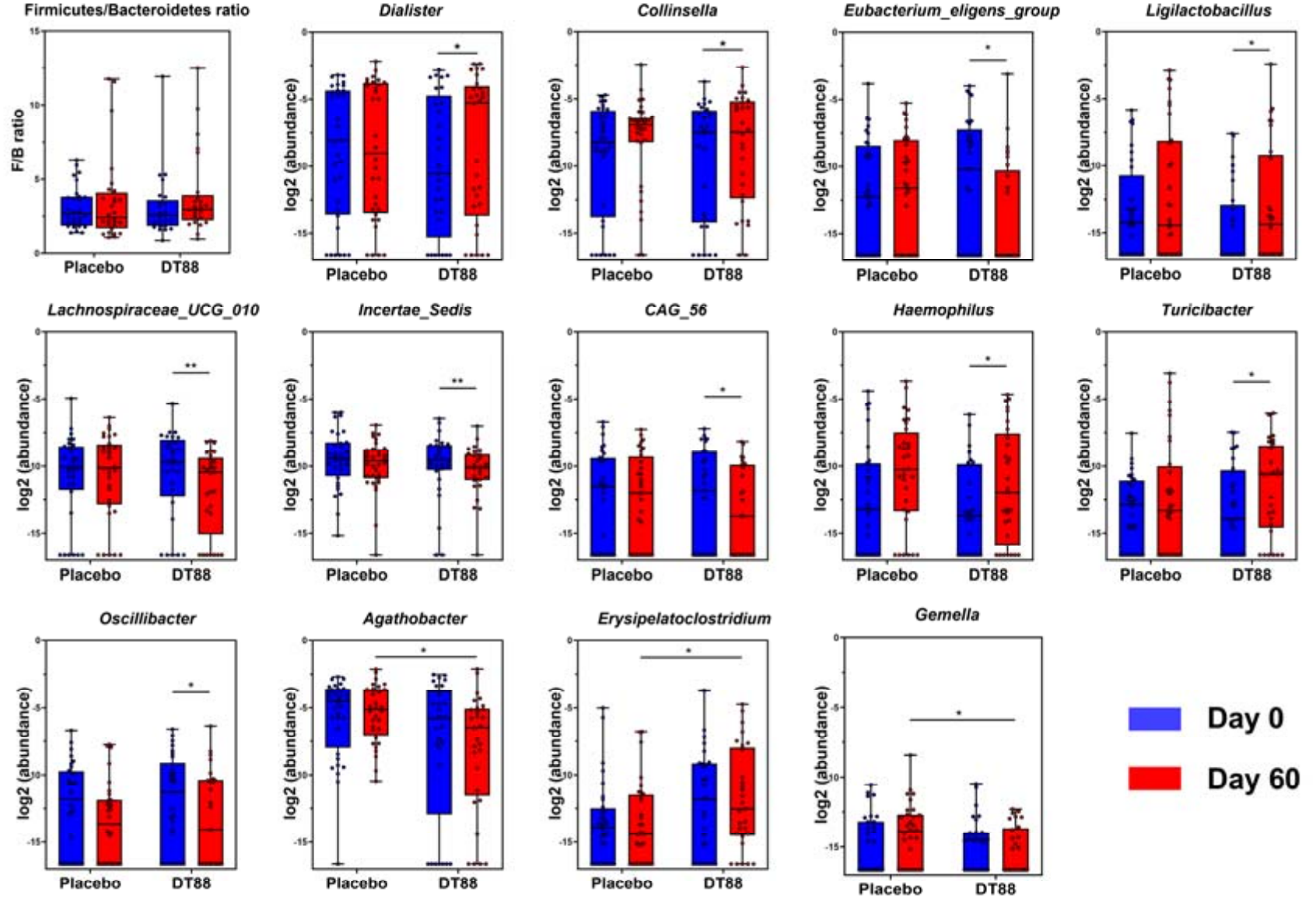
Box plots of differential bacterial genera between the placebo and DT88 groups.

**Figure 5.**
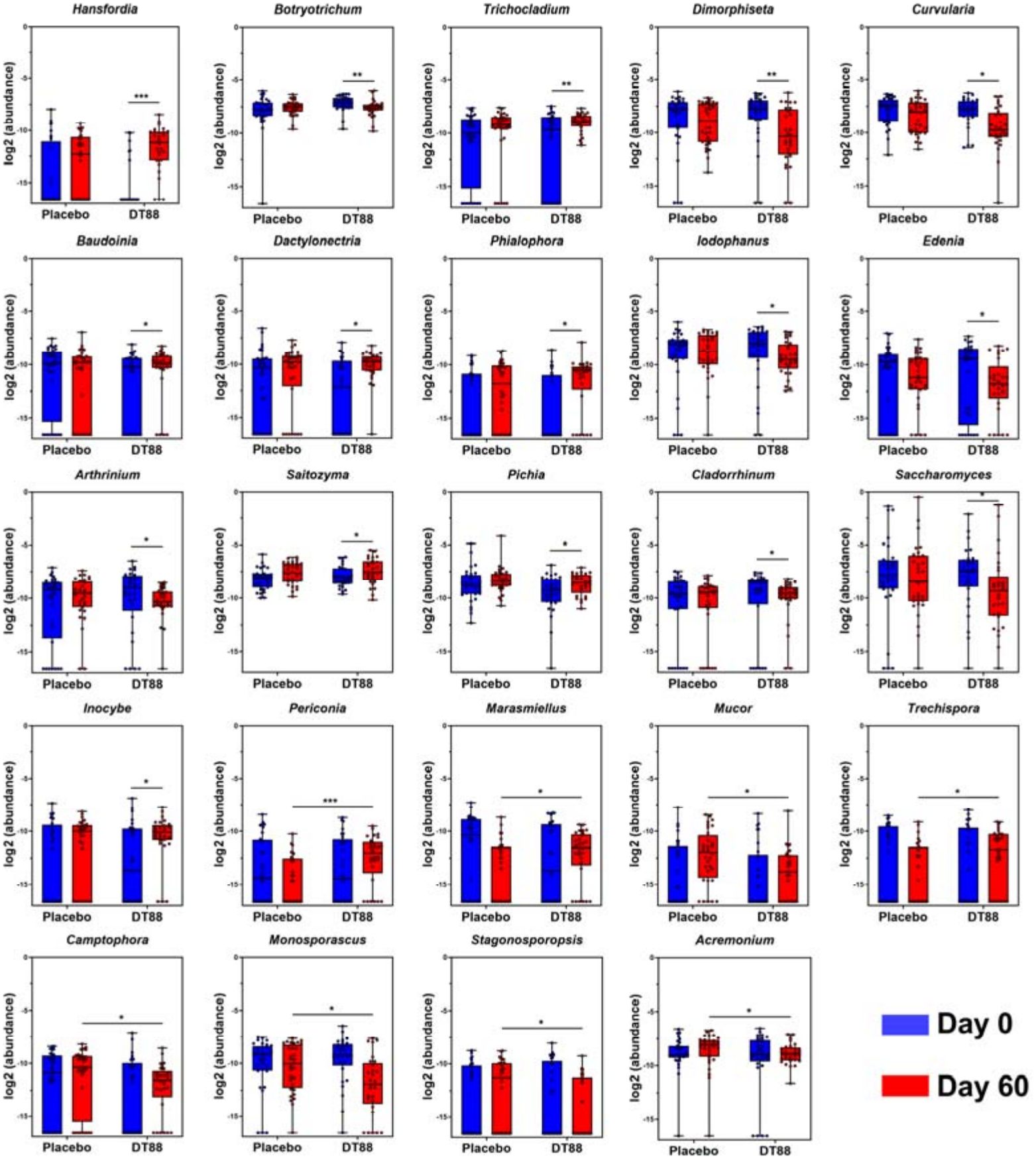
Box plots of differential fungal genera between the placebo and DT88 groups.

Blood biochemistry and immune factors were measured in all participants, and male sex hormone was measured in male participants (placebo, n=17; DT88, n=15) before and after intervention (Table S2). At baseline, adenosine deaminase, magnesium, fasting blood glucose (GLU), luteinising hormone and prolactin (PRL) differed between groups (*p*<0.05); no other baseline differences were found. After 60 days, 25 indices changed in the placebo group and 27 in the DT88 group (*p*<0.05). In a linear mixed-effects model adjusted for baseline, PRL and GLU were higher in the DT88 group than in the placebo group, within the normal range. Spearman correlation and Mantel tests were used to relate PE-MPs, GLU and PRL to the differential microbiota. No associations were found for bacteria. For fungi, PE correlated positively with *Iodophanus, Trechispora* and *Monosporascus*, and GLU with *Baudoinia* and *Iodophanus* (all *p* <0.05; Figs. 6-7).

**Figure 6.**
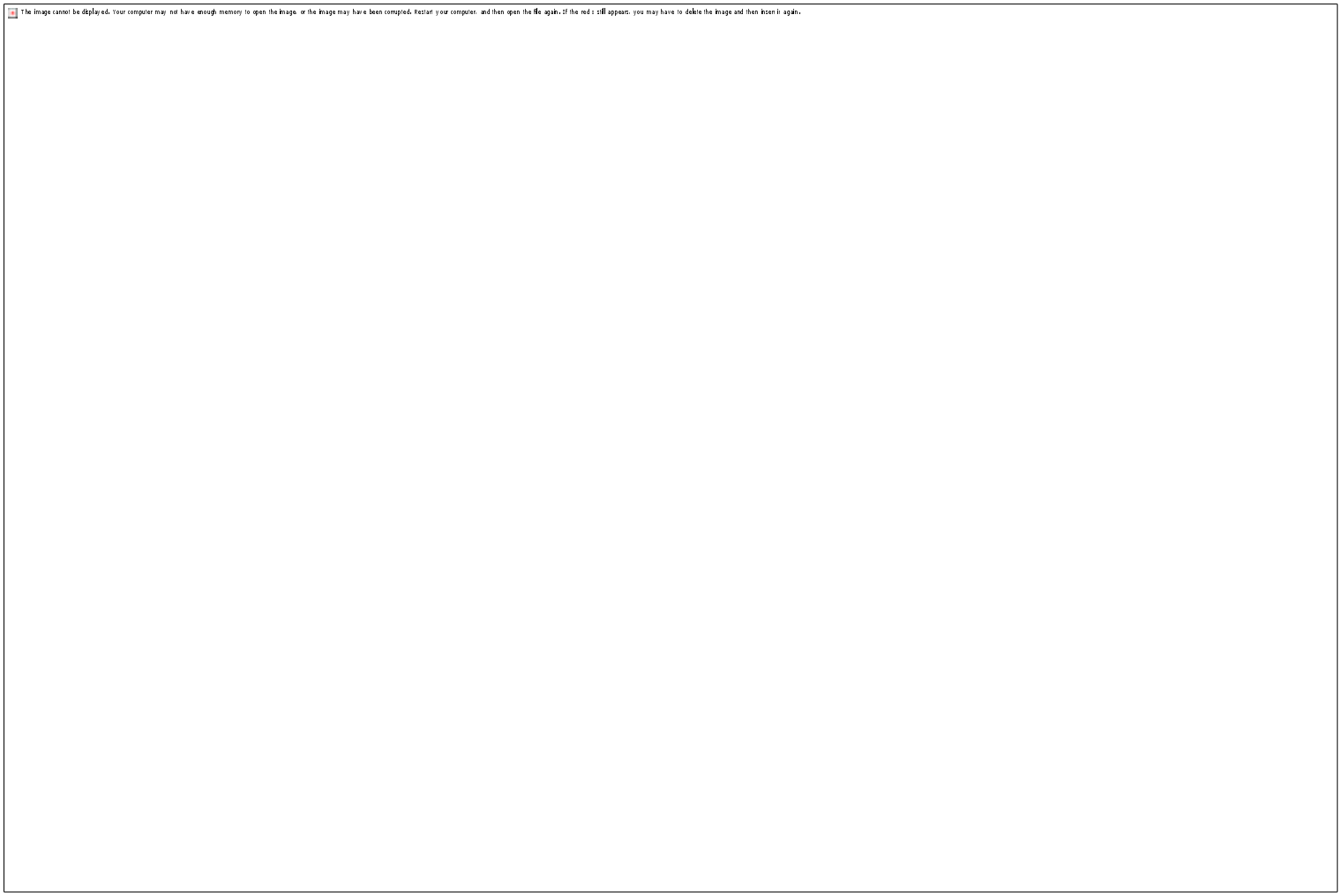
Correlation analysis between differential indicators and the gut bacterial community. * indicates 0.01 < *p* ≤ 0.05, ** indicates 0.001 < *p* ≤ 0.01, and *** indicates *p* ≤ 0.001.

Fecal metabolomics identified 269 differentially abundant metabolites (*p* <0.05), of which 86 increased, including morin, kaempferol, quercetin 3-sulfate, 10-hydroxy-2E-decenoic acid and cholic acid (Fig. S8). GLU correlated with 22-hydroxydocosanoate, N-lactoylleucine and D-2-aminopentanoic acid, and PRL with loliolide (*p* <0.05; Fig. S9).

## Discussion

Here we asked whether the MPs-binding and excretion-promoting activity of DT88 documented in vitro and in rodents ^[15]^ extends to humans. In this 60-day randomized, double-blind, placebo-controlled trial, fecal total MPs decreased from 33.15 to 6.02 items/g dry weight in the DT88 group, and PE decreased by 9.12 items/g. Previous work has extensively described the prevalence of MPs in the environment, food and humans and their associations with metabolic, immune and reproductive outcomes, yet strategies to lower the human MPs burden remain largely confined to in vitro adsorption and animal models. A preliminary two-stage crossover study of 10 participants reported a 45% increase in fecal MPs excretion after chitosan ^[21]^, but its conclusions were limited by the small sample and the absence of a placebo arm. We used a randomized, double-blind, placebo-controlled design. After 60 days, fecal total MPs fell substantially in the DT88 group, and placebo-referenced decomposition attributed 19.11 items/g of the total decline, and 8.85 items/g of the PE decline, to DT88. This reference design attenuates placebo effects and spontaneous fluctuation, allowing the DT88-specific effect to be estimated. In a word, these results move MPs research from exposure description and risk assessment towards prevention and therapeutic intervention.

In this study, fecal MPs concentrations fell rather than rose after DT88 supplementation, whereas the chitosan studies cited above reported increased fecal excretion ^[21,22]^. We interpret our findings within a depletion model. Fecal MPs concentration at any time point reflects the balance between ongoing ingestion and the standing pool of particles retained in the gut lumen and mucus layer; under continuous environmental exposure this retained pool approaches a steady state. DT88 cells adsorb and co-aggregate particles ^[15,23,24]^ and thereby raise the rate at which the retained pool is carried into stool. Enhanced clearance sustained across 60 days draws this pool down, so that fecal concentration falls below its pre-intervention steady state and approaches a new equilibrium set largely by ingestion. On this account the day-60 measurement indexes the residual gut MPs load after 60 days of enhanced clearance rather than the instantaneous excretion rate, and a decline in fecal MPs is the expected endpoint signature of increased clearance over an intervention of this length.

The depletion model makes predictions that the present design cannot evaluate. Because fecal samples were collected only at baseline and at day 60, the early rise in fecal MPs output that the model predicts was not captured, and the trajectory between the two time points is unobserved. MPs were quantified as a concentration (items/g dry weight) rather than as total daily output, so a contribution from changes in stool mass or water content cannot be formally excluded, although both arms received identical excipients, including fructo-oligosaccharides and galacto-oligosaccharides, which limits differential dilution between groups. Serial sampling during the first weeks of supplementation, paired with measurement of total daily fecal output and gut transit time, is required to test the model directly and is planned for future studies.

The effect of DT88 differed across polymers. The extent to which ingested MPs are retained, translocated or excreted depends on polymer composition, particle size and surface properties ^[25-30]^. In this trial, PE showed the largest decline, PETG, PET and EVA changed in the same direction, and PP, PA and PS changed little. This pattern is consistent with differences in polymer density, surface hydrophobicity and size distribution. The hydrophobic surface of PE favors bacterial attachment ^[15,24]^, making it more readily captured and co-aggregated by bacterial cells ^[23,24]^. In vitro, the amounts of PS and PET adsorbed by lactic acid bacteria varies with polymer type and particle size ^[24]^. Although the effect size differed among polymers, the concordant decline across several polymer classes produced a net reduction in total fecal MPs, suggesting that DT88 has broad-spectrum activity against fecal MPs ^[15-17,20]^. Whether this activity extends to populations with different MPs exposure profiles requires testing in more diverse cohorts ^[29,30]^.

Among the 44 participants with paired blood samples, total blood MPs concentrations did not differ significantly between the DT88 and placebo groups (*p*=0.320). We interpret this result as inconclusive regarding the effect of DT88 on blood and tissue MPs burden. Whether blood MPs concentrations can track intervention-induced changes in tissue MPs burden remains unvalidated. A review and synthesis of the published literature is provided in Supplementary Information S3. The synthesis identified only three relevant human studies, which reported modest cross-sectional correlations between blood and tissue or cerebrospinal fluid measurements (median reported correlation coefficient, 0.38 [range, 0.30-0.40]).

Accumulating evidence links plastic particles to gut microbial dysbiosis, and probiotic intervention may improve gut health ^[2,15]^. In this study, 13 bacterial genera changed, including an increase in *Ligilactobacillus*, and 26 fungal genera shifted. The increase in *Ligilactobacillus* is consistent with previous work in which *L. plantarum* increased lactobacilli and attenuated particle-induced intestinal inflammation and barrier injury ^[15-17]^. The fungal community shifted toward a lower abundance of common environmental fungi such as *Curvularia, Mucor* and *Acremonium*, directionally consistent with a lower inflammatory burden ^[31,32]^. Because the gut microbiota interacts bidirectionally with the host through co-metabolites ^[33]^, we also profiled the fecal metabolome; DT88 altered 269 metabolites, of which 86 increased, including morin, kaempferol and quercetin 3-sulfate, flavonoids with antioxidant and anti-inflammatory activity ^[34]^, and cholic acid, indicating altered bile-acid metabolism ^[35]^. Collectively, these findings suggest that DT88 may improve gut health by enriching beneficial taxa and modulating host metabolism.

The effects of DT88 on blood biochemistry are of interest. In a 6-week randomized controlled trial of 156 overweight men and women, probiotic capsules (*L. acidophilus* La5 and *B. animalis* subsp. *lactis* Bb12) produced a significantly higher fasting glucose than placebo capsules (difference 0.15 ± 0.07 mmol/L, *p*=0.037), whereas probiotic yogurt did not significantly change fasting glucose ^[36]^. Similarly, fasting glucose rose slightly in the DT88 group and was unchanged in placebo (*p*=0.045), suggesting that DT88 may modulate glucose homeostasis rather than simply raise glucose. PRL is a pleiotropic hormone with metabolic actions ^[37-39]^; in our trial it rose from 121.38 to 224.31 μIU/mL in the DT88 group and from 193.4 to 202.27 in placebo, both within the normal range. Together with the glucose change, this pattern may reflect adaptive regulation through the gut-endocrine axis rather than endocrine disturbance. Collectively, the effects of DT88 extend beyond physical adsorption and are accompanied by remodelling of the microbiota-metabolite network.

In summary, compared with placebo, 60 days of *L. plantarum* DT88 supplementation increased the fecal clearance of MPs and PE from the gut. Our findings provide the first clinical evidence that the gut burden of MPs and their associated pollutants can be reduced without dietary or behavioral restriction. This offers a scalable, low-cost option for population-level intervention against plastic pollution and a starting point for studies of dose, duration and long-term outcomes.

## Methods

### 4.1 Trial design and oversight

This was a randomized, double-blind, placebo-controlled, parallel-group trial conducted in accordance with the Declaration of Helsinki and approved by the Ethics Committee of Sun Yat-sen University Cancer Center Gansu Hospital (approval no. A202311030072). The trial was registered at the Chinese Clinical Trial Registry (ChiCTR2300078354). The intervention ran from 5 December 2023 to 3 February 2024.

### 4.2 Participants

Eligible participants were adults aged 18-45 years with a self-reported frequency of gastrointestinal and respiratory MPs exposure of at least 14 times per week during the preceding week. Exclusion criteria were severe systemic disease or infection, antibiotic use within 3 months, use of supplements or microbiota-modifying products within 1 week, pregnancy or lactation, and inability to provide samples. All participants gave written informed consent. Of 68 enrolled and randomly assigned individuals, 3 withdrew because they could not attend sample collection and 2 had adherence below 95%; these five were excluded after randomization, and 63 were analyzed (DT88, n=30; placebo, n=33).

### 4.3 Randomization and blinding

Participants were randomly assigned 1:1 by a central interactive web response system (IWRS) using simple randomization. The system returned the allocation immediately and logged the time, ensuring allocation concealment. DT88 and placebo were identical in appearance, taste and packaging. Participants, investigators and outcome assessors were blinded, and samples were submitted by code. Participants recorded daily intake videos with a time stamp. Adherence was calculated as days taken divided by total days, and adherence below 95% was a protocol deviation. Unblinding was permitted only for a serious adverse event when knowledge of allocation was essential for management.

### 4.4 Intervention

The DT88 group took one sachet of lyophilized DT88 powder (1×10^10^ CFU) after a meal each day; the placebo group received the identical matrix without live bacteria. Excipients were identical in both groups and included fructo-oligosaccharides, galacto-oligosaccharides, strawberry powder and blueberry powder. The intervention lasted 60 days.

### 4.5 Sample collection and outcomes

Fecal samples were collected at baseline and day 60, snap-frozen in liquid nitrogen and stored at -80 °C. Blood was collected after an overnight fast of at least 10 h into glass vacuum tubes. Fecal MPs were measured by Raman micro-spectroscopy and blood MPs by Py-GC/MS. Fecal samples were also used for 16S rRNA/ITS1 sequencing and untargeted metabolomics. Blood was used for biochemistry and immune factors in all participants, and for male sex hormones in male participants.

### 4.6 Fecal MPs analysis

Samples were pre-treated and digested, and spectra were acquired particle by particle by Raman micro-spectroscopy (532 nm excitation, 600 g/mm grating, mostly 50× objective). After polynomial subtraction of the fluorescence background, peak positions were detected and polymers were identified against the Open Specy database (HQI>70). Results are expressed as items/g dry weight and classified by polymer, size, shape and color. Analysis was blinded to sample code.

### 4.7 Blood microplastic analysis

Blood MPs were measured by pyrolysis gas chromatography-mass spectrometry (Py-GC/MS). Samples were weighed, dried at 60 °C to constant weight, washed with ethanol and n-hexane to remove impurities, and extracted with organic solvents. The extract was concentrated to approximately 1 g at 80 °C, transferred to a pyrolysis crucible, and analyzed after the solvent had evaporated. Instrumentation comprised a Frontier EGA/PY-3030D pyrolyser, a Shimadzu GC-2030 gas chromatograph and a GCMS-QP2020NX mass spectrometer. Pyrolysis was performed at 550 °C for 12 s with an interface temperature of 300 °C. Separation used an Rtx-5MS column (30 m × 0.25 mm × 0.25 μm) with a split ratio of 5:1, an injector temperature of 320 °C, a column flow of 1 mL/min and a temperature programme of 40 °C (2 min) to 320 °C (14 min) at 20 °C/min. Mass spectra were acquired in full-scan mode at 70 eV over m/z 29-600 with a source temperature of 230 °C. Calibration curves were constructed for 13 polymers (PS, PE, PP, PMMA, PVC, PC, PET, PA6, PA66, PLA, PBAT, PU and POM) using characteristic pyrolysates and indicator ions (R^2^=0.993-0.999), and limits of quantification were 0.02-0.20 μg. Procedural blanks were run with each batch and contained no target polymer. Results are expressed as μg/g, with detection rates and the proportion below three times the limit of quantification reported.

### 4.8 Gut microbiota, fecal metabolome and blood biochemistry

Fecal DNA was extracted, and the 16S rRNA V3-V4 region and the ITS1 region were amplified and denoised with QIIME2/DADA2. α-Diversity was assessed with Chao1, ACE, Shannon, Simpson and PD_Whole_Tree, and β-diversity with Binary-Jaccard NMDS and PERMANOVA. Genus-level differences were tested with Wilcoxon tests. Fecal metabolomics used LC-QTOF in positive and negative ion modes; metabolites with VIP>1 in OPLS-DA were selected, and differential metabolites were annotated by KEGG and Feces disease signatures enrichment in MetaboAnalyst. Biochemistry was measured with an automated chemiluminescence analyser, and male sex hormones (FSH, E2, LH, PRL, PROG and TEST) were measured with the same analyser in male participants only (placebo, n=17; DT88, n=15). And, IL-1β, IL-4, IL-6, IL-10 and TNF-α were measured by ELISA.

### 4.9 Statistical analysis

Within-group changes were tested with paired t tests or Wilcoxon signed-rank tests, and between-group comparisons with Welch t tests or Mann-Whitney U tests. The day-60 between-group difference in fecal MPs was estimated by ANCOVA with baseline as a covariate, and reported as the mean difference with 95% CI. The physiological indices were compared with a linear mixed-effects model adjusted for baseline. Analyses used Python 3.11 (NumPy, SciPy, pandas) and R 4.2.2 (vegan, ggplot2). And microbiome analysis were used QIIME2/DADA2.

**Figure 7.**
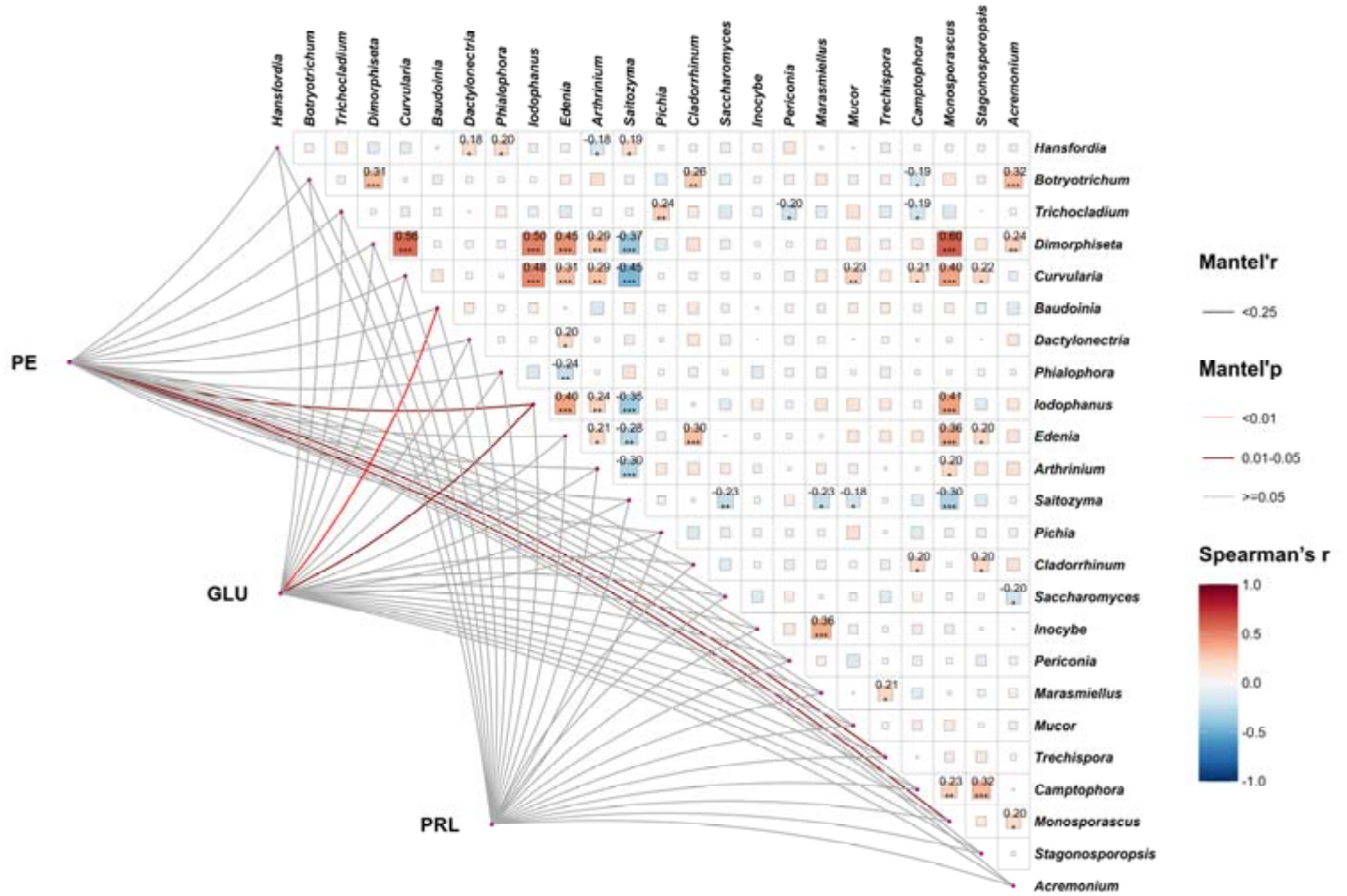
Correlation analysis between differential indicators and the gut fungal community. * indicates 0.01 < *p* ≤ 0.05, ** indicates 0.001 < *p* ≤ 0.01, and *** indicates *p* ≤ 0.001.

## Data Availability

All data produced in the present study are available upon reasonable request to the authors.

## Data availability

De-identified participant data, microplastic counts, microbiota and metabolomics data are available from the corresponding author on reasonable request.

## Acknowledgements

We thank all participants and the clinical and laboratory staff who contributed to this trial.

## References

[1] Geyer R, Jambeck J R, Law K L. Production, use, and fate of all plastics ever made[J]. Science Advances, 2017, 3(7): e1700782.

[2] Tang K H D, Li R, Li Z, et al. Health risk of human exposure to microplastics: a review[J]. Environmental Chemistry Letters, 2024, 22(3): 1155–1183.

[3] Prata J C, da Costa J P, Lopes I, et al. Environmental exposure to microplastics: an overview on possible human health effects[J]. Science of the Total Environment, 2020, 702: 134455.

[4] Zhu M, Li X, Lin W, et al. Microplastic particles detected in fetal cord blood, placenta, and meconium: a pilot study of nine mother-infant pairs in South China[J]. Toxics, 2024, 12: 850.

[5] Wang T, Yi Z, Tan Y, et al. Detection of micro- and nanoplastics in cerebrospinal fluid and blood: implications for brain diseases[J]. Ecotoxicology and Environmental Safety, 2026, 309: 119614.

[6] Cui C, Guo Z, Liu Y, et al. Tissue-specific distribution of microplastics in human blood and carotid plaques: a paired sample analysis[J]. Environment International, 2025, 203: 109743.

[7] Xu H, Dong C, Yu Z, et al. Detection and analysis of microplastics in tissues and blood of human cervical cancer patients[J]. Environmental Research, 2024, 259: 119498.

[8] Xu H, Dong C, Zhang B, et al. The role of microplastics in elevated risk and tissues metabolic alterations in uterine fibroid of female patients[J]. Environmental Pollution, 2025, 374: 126251.

[9] Sun H, Su X, Mao J, et al. Microplastics in maternal blood, fetal appendages, and umbilical vein blood[J]. Ecotoxicology and Environmental Safety, 2024, 287: 117300.

[10] Schwabl P, Köppel S, Königshofer P, et al. Detection of various microplastics in human stool: a prospective case series[J]. Annals of Internal Medicine, 2019, 171(7): 453–457.

[11] Jenner L C, Rotchell J M, Bennett R T, et al. Detection of microplastics in human lung tissue using μFTIR spectroscopy[J]. Science of the Total Environment, 2022, 831: 154907.

[12] Horvatits T, Tamminga M, Liu B, et al. Microplastics detected in cirrhotic liver tissue[J]. EBioMedicine, 2022, 82: 104147.

[13] Massardo S, Verzola D, Alberti S, et al. MicroRaman spectroscopy detects the presence of microplastics in human urine and kidney tissue[J]. Environment International, 2024, 184: 108444.

[14] Nihart A J, Garcia M A, El Hayek E, et al. Bioaccumulation of microplastics in decedent human brains[J]. Nature Medicine, 2025, 31(4): 1114–1119.

[15] Teng X, Zhang T, Rao C, et al. Novel probiotics adsorbing and excreting microplastics in vivo show potential gut health benefits[J]. Frontiers in Microbiology, 2024, 15: 1522794.

[16] Shi L, Teng X, Wu C, et al. Lactic acid bacteria reduce polystyrene micro- and nanoplastics-induced toxicity through their bio-binding capacity and gut environment repair ability[J]. Environmental Pollution, 2025, 366: 125288.

[17] Shi L, Wu C, Wang Y, et al. Lactobacillus plantarum reduces polystyrene microplastic induced toxicity via multiple pathways[J]. Journal of Hazardous Materials, 2025, 489: 137669.

[18] Marfella R, Prattichizzo F, Sardu C, et al. Microplastics and nanoplastics in atheromas and cardiovascular events[J]. New England Journal of Medicine, 2024, 390(10): 900–910.

[19] Yan Z, Liu Y, Zhang T, et al. Analysis of microplastics in human feces reveals a correlation between fecal microplastics and inflammatory bowel disease status[J]. Environmental Science & Technology, 2022, 56(1): 414–421.

[20] Zhao L, Wei Z, Wang Y, et al. Lactiplantibacillus plantarum ZP-6 mitigates polystyrene nanoplastics-induced liver damage in colitis mice via the gut-liver axis[J]. Frontiers in Microbiology, 2025, 16: 1626941.

[21] Casella C, Cornelli U, Ballaz S, et al. Preliminary study on PCC-chitosan’s ability to enhance microplastic excretion in human stool[J]. Foods, 2025, 14(13): 2190.

[22] Liu D, Shimizu M. Ingesting chitosan can promote excretion of microplastics[J]. Scientific Reports, 2025, 15: 14041.

[23] Kobayashi K, Ogawa M, Mochizuki J, et al. Lactobacillus delbrueckii subsp. bulgaricus 2038 and Streptococcus thermophilus 1131 suppress polystyrene nanoplastic transcellular permeability and internalization by intestinal epithelial cells[J]. Scientific Reports, 2026, 16: 9109.

[24] Kim G, Awais M, Lee J, et al. Physicochemical adsorption and entrapment of polystyrene and poly(ethylene terephthalate) micro/nanoplastics by a food-associated Lactiplantibacillus pentosus strain isolated from Korean traditional soy sauce[J]. Environmental Technology & Innovation, 2026, 43: 105149.

[25] Luo D, Chu X, Wu A, et al. Mass balance tracing of in vivo biodistribution, relocation, and excretion of europium-doped micro/nanoplastics in rats[J]. Environmental Science & Technology, 2026, 60: 7774–7787.

[26] Shelver W L, McGarvey A M, Billey L O. Disposition of [14C]-polystyrene microplastics after oral administration to lactating sheep[J]. Food Additives & Contaminants: Part A, 2024, 41: 1132–1143.

[27] Shelver W L, McGarvey A M, Billey L O, et al. Fate and disposition of [14C]-polystyrene microplastic after oral administration to laying hens[J]. Science of the Total Environment, 2024, 909: 168512.

[28] Shelver W L, McGarvey A M, Billey L O, et al. Absorption, distribution, and elimination of [14C] polyethylene terephthalate nanoplastics in lactating sheep upon oral administration[J]. Science of the Total Environment, 2025, 1002: 180633.

[29] Rodríguez-Gutiérrez J, Torres-Agullo A, Lacorte S, et al. First study on the toxicokinetic approach of MNPs in an environmentally exposed human population[J]. Environmental Pollution, 2026, 406: 128688.

[30] Tu P, Xie J, Li X, et al. What drives microplastic exposure in human blood and feces? Machine learning reveals potential key influencing factors[J]. Environmental Science & Technology, 2026, 60: 1040–1050.

[31] Wu X, Xia Y, He F, et al. Intestinal mycobiota in health and diseases: from a disrupted equilibrium to clinical opportunities[J]. Microbiome, 2021, 9(1): 60.

[32] Yan Q, Li S, Yan Q, et al. A genomic compendium of cultivated human gut fungi characterizes the gut mycobiome and its relevance to common diseases[J]. Cell, 2024, 187(12): 2969–2989.e24.

[33] Postler T S, Ghosh S. Understanding the holobiont: how microbial metabolites affect human health and shape the immune system[J]. Cell Metabolism, 2017, 26(1): 110–130.

[34] Chiu H F, Venkatakrishnan K, Golovinskaia O, et al. Gastroprotective effects of polyphenols against various gastro-intestinal disorders: a mini-review with special focus on clinical evidence[J]. Molecules, 2021, 26(7): 2090.

[35] Chiang J Y L, Ferrell J M. Bile acid receptors FXR and TGR5 signaling in fatty liver diseases and therapy[J]. American Journal of Physiology-Gastrointestinal and Liver Physiology, 2020, 318(3): G554–G573.

[36] Ivey K L, Hodgson J M, Kerr D A, et al. The effects of probiotic bacteria on glycaemic control in overweight men and women: a randomised controlled trial[J]. European Journal of Clinical Nutrition, 2014, 68(4): 447–452.

[37] Macotela Y, Ruiz-Herrera X, Vázquez-Carrillo D I, et al. The beneficial metabolic actions of prolactin[J]. Frontiers in Endocrinology, 2022, 13: 1001703.

[38] Chasseloup F, Bernard V, Chanson P. Prolactin: structure, receptors, and functions[J]. Reviews in Endocrine and Metabolic Disorders, 2024, 25(6): 953–966.

[39] Bernard V, Young J, Binart N. Prolactin-a pleiotropic factor in health and disease[J]. Nature Reviews Endocrinology, 2019, 15(6): 356–365.

